# Cognitive Effects of a Web-Based Conversational Intervention across Plasma Neurofilament Light Chain Levels in Older Adults: A Randomized Controlled Trial

**DOI:** 10.64898/2026.12.12.26370327

**Authors:** Kumi Watanabe Miura, Takuya Sekiguchi, Kosuke Fukumori, Kazumi Kumagai, Hikaru Sugimoto, Mihoko Otake-Matsuura

## Abstract

**INTRODUCTION:** Remote conversational interventions offer a potentially accessible approach to cognitive health promotion, yet their efficacy remains to be established. Moreover, whether cognitive benefits extend to individuals with elevated neurodegeneration-related biomarkers remains unclear. This study evaluated the cognitive effects of a remote group conversational intervention and explored whether intervention responses varied according to individual characteristics, particularly baseline neurodegeneration-related biomarkers.

**METHODS:** We conducted a randomized controlled trial with an open-label, two-arm, parallel-group design. Participants aged ≥ 65 years were randomly assigned to an intervention or a control group. The intervention group engaged in Photo-Integrated Conversation Moderated by Application version 2, a remote group conversational intervention every 2 weeks over 6 months. The primary outcome was verbal fluency, assessed using phonemic and semantic fluency tasks. Secondary outcomes included comprehensive cognitive assessments, such as the Mini-Mental State Examination, Logical Memory I and II, and Verbal Paired Associates I and II, and evaluations of frailty, loneliness, and well-being. Intervention effects were analyzed using a mixed linear model. Baseline neurodegeneration-related biomarkers, including plasma neurofilament light chain (NfL), tau plasma, and tau in neuron-derived extracellular vesicles, were examined as potential effect modifiers.

**RESULTS:** The intervention group exhibited significantly better maintenance of immediate recall performance in Logical Memory I than the control group. Additionally, immediate recall performance declined substantially over time in individuals in the control group as baseline NfL levels increased, whereas it was significantly preserved in intervention group participants with similarly advanced baseline NfL levels.

**DISCUSSION:** These findings suggest that remote conversational interventions may benefit specific cognitive functions in older adults and that the sign of underlying neurodegeneration at baseline may not preclude such benefits.

## 1. BACKGROUND

The 2024 Lancet Commission report highlighted that nearly 45% of dementia cases could theoretically be prevented or delayed by addressing 14 modifiable factors, including social isolation [1]. Reflecting the growing body of evidence, the WHO, in its revised 2026 guideline, introduced a new conditional recommendation for social activity interventions to reduce the risk of cognitive decline and dementia [2]. Nevertheless, the guideline also highlighted the limited evidence regarding heterogeneity in intervention effects across subgroups defined by individual characteristics.

One potential source of heterogeneity in intervention response could be individuals’ underlying neurodegenerative status. Neurodegenerative pathological changes can begin before the onset of clinical cognitive decline and may progress even in cognitively unimpaired individuals. Plasma neurofilament light chain (NfL) and tau proteins are increasingly recognized as key biomarkers for assessing neurodegeneration [3]. The level of NfL, a marker of axonal damage, is elevated in individuals with mild cognitive impairment (MCI) and Alzheimer’s disease (AD) [4,5], reflecting ongoing neurodegenerative processes. Similarly, tau proteins, particularly phosphorylated tau and neuron-derived extracellular vesicle-associated tau (NDEV-Tau), are closely linked to AD pathology [6,7] and may serve as early indicators of disease progression. However, individuals with similar levels of neuropathology may exhibit different levels of cognitive function. Larger social network sizes may attenuate the association between neurofibrillary tangles and poor cognitive function [8]. This raises the question of whether comparable cognitive benefits can be achieved through interventions in the presence of underlying neurodegenerative changes.

Among social activities, conversation is a cognitively demanding social activity that engages multiple cognitive processes, including language, memory, attention, and executive functions [9]. Given its potential to provide both social engagement and cognitive stimulation, our research team has investigated the effects of structured conversational interventions on cognitive function through randomized controlled trials (RCTs) [10–12]. In a series of RCTs conducted by this research team, a 12-week face-to-face structured group conversation intervention moderated by a robot produced improved verbal fluency [10]. A subsequent trial examined whether blood-based neurodegeneration biomarkers modified the effects of this intervention [11]. Conversely, the 12 weeks of a remote conversational intervention trial, photo-Integrated Conversation Moderated by Application (PICMOA) trial, tested during the coronavirus disease 2019 pandemic, did not yield cognitive benefits [12].

The WHO guideline highlights the need for further research comparing the effects of digital and face-to-face social interactions [2]. Together with the mixed findings from previous conversational intervention trials, this underscores the need to clarify the cognitive effects of remote conversational interventions. In evaluating these effects in older adults, it is also important to consider whether underlying neurodegenerative changes may influence intervention responses.

Thus, the current trial investigated the medium-term impact of PICMOA version 2 (PICMOA-2), an improved tablet version of the PICMOA intervention, on cognitive function. We also explored whether intervention effects varied according to individual characteristics, particularly baseline neurodegenerative status as indexed by plasma NfL and tau levels.

## 2. METHODS

### 2.1 Study Design

The PICMOA-2 trial was an open-label, 6-month RCT with two parallel groups consisting of an intervention group and a passive control group. This study followed the guidelines of the Consolidated Standards of Reporting Trials (CONSORT) (Figure 1). The detailed protocol was described in a previous paper [13].

**Figure 1.**
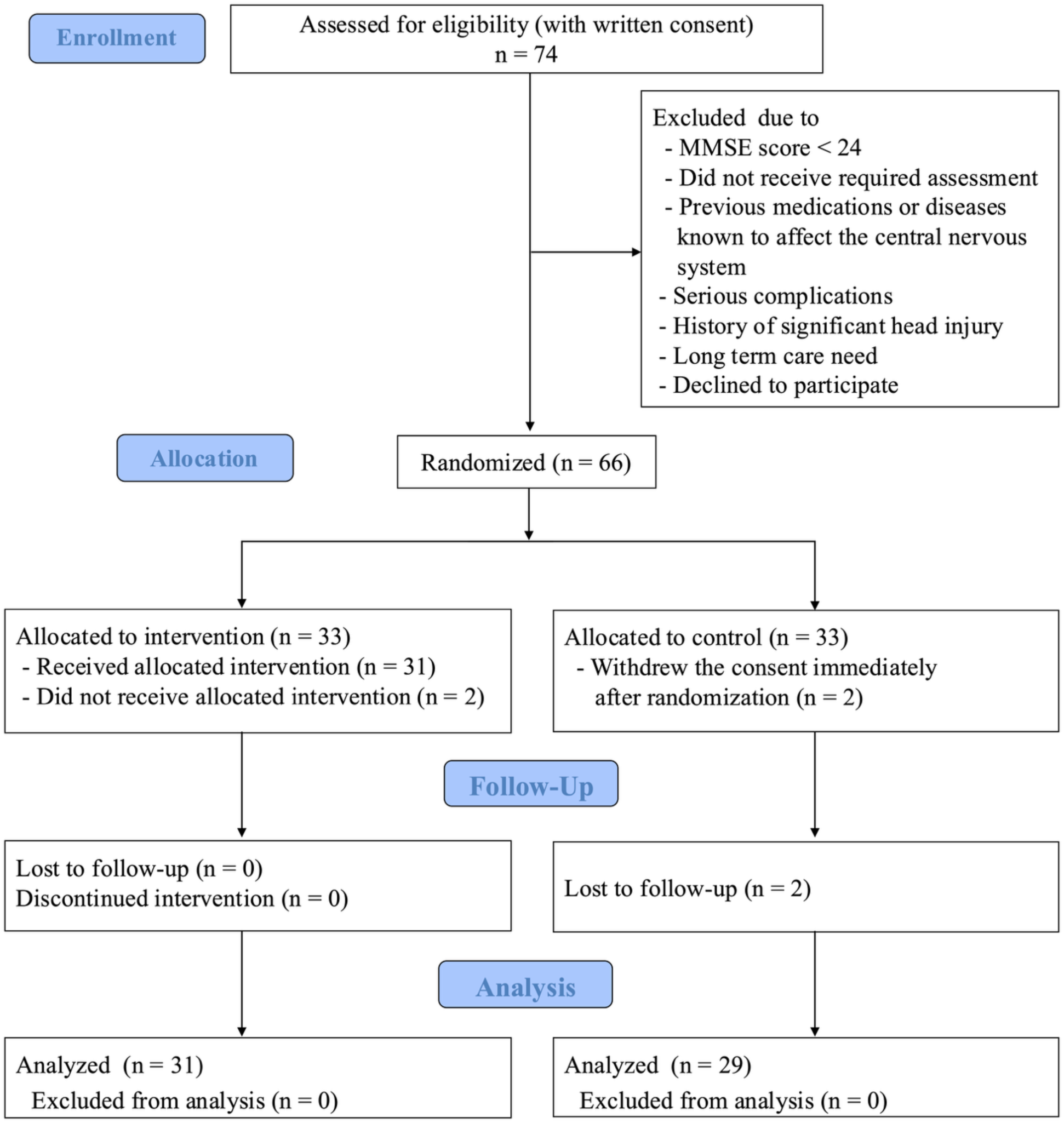
Participant’s flow. MMSE, mini-mental state examination.

### 2.2 Participants

We recruited community-dwelling older adults aged 65 years and above living in Kishiwada City, Osaka Prefecture, Japan. Kishiwada is a metropolitan area with a population of 188,129 as of December 2023 [14]. The inclusion criteria were a Mini-Mental State Examination (MMSE) [15] score of ≥ 24, ability to provide written consent, and capability to participate in the study schedule. The exclusion criteria were a diagnosis of dementia, history of diseases or medications affecting the central nervous system, neurological impairments, serious complications, history of significant head injury, or certification under Japan’s long-term care insurance system. The participant flow is shown in the CONSORT diagram (Figure 1).

Recruitment was conducted through mail invitations to 3,000 randomly selected older adults without long-term care certificates through the municipal government, supplemented by community flyers and local public advertisement. The invitation letters included the eligibility criteria, and interested individuals submitted a postcard enclosed with the invitation to attend the research information session. Those who attended the information session and provided informed consent underwent a detailed screening before final enrollment. Participants in both groups received cash compensation based on study participation time.

### 2.3 Intervention

The PICMOA-2 intervention was a web-based group conversational program delivered via a tablet in the participant’s home. Participants captured daily life photos according to 12 predefined themes over 6 months and engaged in group discussions every two weeks.

Each participant presented two selected photos with a 1-min speech per photo. Subsequently, the other participants engaged in 2-min interactive discussions for each photo. The research staff facilitated the sessions using the PICMOA-2 system and provided timely remote technical support. Each intervention group consisted of four participants. When a participant dropped out, research staff joined the group as substitutes to maintain intervention intensity and engagement.

The research team provided all participants with a smartphone equipped with a custom-developed study application that enabled them to easily capture and submit photos to the system and a Microsoft Surface Go tablet to participate in the session.

### 2.4 Measurements

#### 2.4.1 Cognitive Function

The primary outcome measure was cognitive function, specifically, verbal fluency, which reflects linguistic and executive functions. Trained psychologists administered standardized neuropsychiatric assessments, including the MMSE [15], verbal fluency tasks [16], Logical Memory tests [17], and Verbal Paired Association tests [18].

The MMSE evaluates global cognitive function and consists of 11 question sets, with a total score calculation [15]. Verbal fluency tasks included three semantic fluency tasks, in which participants named animals, sports, and jobs, and three phonemic fluency tasks, where participants generated words starting with specific Japanese characters (a, ka, and shi) within 1 min [16]. Episodic memory was assessed using the Logical Memory and Verbal Paired Associates subtests from the Wechsler Memory Scale-Revised [17]. Logical Memory I and II assessed immediate and delayed recall of two orally presented stories, respectively. Verbal Paired Associates I and II assessed immediate and delayed cued recall of semantically related and unrelated word pairs, respectively. Delayed recall for Logical Memory II and Verbal Paired Associates II was conducted approximately 30 ± 5 min after Logical Memory I and Verbal Paired Associates I.

#### 2.4.2 Plasma NfL, Plasma Tau, and Tau in NDEVs

Plasma NfL, plasma tau, and tau in NDEVs, examined as potential effect modifiers, were assessed using baseline blood samples, which were collected in EDTA-2Na tubes, centrifuged at 2500 × *g* for 15 min at 18 °C within 24 h after sampling, and stored at −80 °C for transport to Osaka University, Osaka, Japan. NDEVs were isolated from plasma using the MagCapture™ Exosome Isolation Kit PS Ver.2 (Fujifilm Wako Pure Chemical Corporation, Osaka, Japan). Plasma NfL, plasma tau, and tau in NDEVs were measured in duplicate with the single-molecule array (Simoa) platform [18] (Quanterix Corporation, Billerica, MA, USA) according to the manufacturer’s instructions. Results with either fatal measurement errors or coefficients of variation greater than 20% were excluded. All measurements were performed at Osaka University. Details of the procedure have been described previously [11].

#### 2.4.3 Frailty

Frailty was assessed using the Kihon Checklist, a self-report scale validated for community-dwelling Japanese older adults [19]. The checklist includes domains such as daily activities, physical strength, nutrition, oral function, mobility, cognitive function, and depression risk. Total scores were analyzed.

#### 2.4.4 Social and Psychological Factors

Loneliness, well-being, health-related quality of life, and divergent thinking were the secondary outcomes. Loneliness was measured using the Japanese version of the University of California, Los Angeles Loneliness Scale-10 [20], with scores ranging from 10 to 40, with higher scores indicating greater loneliness. Psychological well-being was evaluated using the Japanese version of the Five-Item World Health Organization Well-Being Index (WHO-5) [21], with percentage scores between 0 and 100, where higher scores reflect better well-being. Health-related quality of life was assessed using the Health Utilities Index Mark 3 with a multi-attribute utility score ranging from −0.36 to 1.00 [22]. Divergent thinking was measured using an alternative uses task from the S-A Creativity Test [23], which requires participants to generate alternative uses for common objects within 5 min. Scoring was based on a formula developed by the Tokyo Shinri Corporation.

### 2.5 Covariates

Demographics included age, sex, education level, and social isolation. Social isolation was assessed using the Japanese version of the Lubben Social Network Scale-6 [24].

### 2.6 Sample Size Calculation

The sample size was determined using G*Power software [25], assuming a medium effect size of 0.25, a power of 95%, two-sided hypothesis test, analysis of variance model over time, and a significance level of 5%. A total of 65 participants were required, accounting for a dropout rate of 20%.

### 2.7 Randomization and Blinding

Stratified block randomization with block sizes of two, four, and six was performed using the University Hospital Medical Information Network system [26] to ensure an equal allocation ratio. Stratification factors included sex and MMSE scores, dividing participants into those with scores of ≥ 28 and < 28. Outcome assessors were blinded to the group assignments to minimize assessment bias.

### 2.8 Statistical Analysis

Intervention effects were evaluated using linear mixed models with random intercepts. The model included fixed effects for group assignment (control: 0, intervention: 1), time (pre: 0, post: 1), and interaction between groups and time. Secondary analyses were employed to examine whether baseline neurobiomarkers influenced intervention effects. Biomarker values were log-transformed prior to model inclusion. Analyses were conducted using R version 4.3 software (R Core Team, Vienna, Austria). The lmer functions from the lme4 package [27] were applied for the linear mixed models. Statistical significance was set at *P* < .05.

### 2.9 Ethical Considerations

This trial was approved by the Ethics Committee of RIKEN (RIKEN-W1-2022-063) and registered with the University Hospital Medical Information Network Clinical Trial Registry (UMIN000050877). All participants provided written informed consent before enrollment, and the data management procedures complied with the ethical guidelines for clinical research in Japan.

## 3. RESULTS

Participant recruitment began in April 2023 with an initial enrollment of 74 participants (Figure 1). After randomization, 66 participants were assigned to the intervention (n = 33) or control groups (n = 33). The final analysis included data from 60 participants who completed both the intervention and pre- and post-assessments (intervention group, n = 31; control group, n = 29). No unexpected or adverse effects were observed in either group. Table 1 provides an overview of participants’ baseline characteristics.

**Table 1.** Baseline measurements by intervention and control groups.

| **Characteristic** | **Control**<br>(n = 29) | **Intervention**<br>(n = 31) |
|  | Frequency (%)/ Mean (SD) |  |
|---|---|---|
| **Demographics** |  |  |
| Age | 73.97 (5.05) | 71.77 (4.46) |
| Sex |  |  |
| Female | 16 (55%) | 17 (55%) |
| Male | 13 (45%) | 14 (45%) |
| Education |  |  |
| < 13 years | 12 (41%) | 14 (45%) |
| ≥ 13 years | 17 (59%) | 17 (55%) |
| Lubben Social Network Scale | 19.24 (5.08) | 15.23 (5.51) |
| **Outcomes** |  |  |
| Category Fluency (mean of three tasks) | 13.99 (3.05) | 13.22 (2.79) |
| Letter Fluency (mean of three tasks) | 11.20 (3.54) | 10.60 (3.44) |
| Logical Memory I | 21.21 (6.08) | 19.81 (5.78) |
| Logical Memory II | 15.45 (5.87) | 14.23 (5.93) |
| Verbal Paired Associates I | 15.24 (2.97) | 13.65 (3.45) |
| Verbal Paired Associates II | 5.55 (1.21) | 5.61 (1.58) |
| Mini-Mental State Examination | 28.14 (1.64) | 27.97 (1.74) |
| Kihon Checklist* | 3.54 (2.74) | 3.43 (2.19) |
| UCLA Loneliness | 17.21 (4.27) | 19.52 (5.40) |
| WHO-5 | 76.41 (13.24) | 69.55 (15.58) |
| Health Utilities Index 3 | 0.76 (0.19) | 0.75 (0.20) |
| Alternative Uses Task (S-A test) | 34.90 (12.25) | 31.87 (14.13) |
| **Blood-based neurobiological status** |  |  |
| Plasma neurofilament light chain (NfL) | 21.04 (9.56) | 18.95 (12.33) |
| Plasma Tau | 2.49 (0.73) | 3.12 (2.65) |
| Tau in neuron-derived extracellular vesicles (NDEVs) | 0.20 (0.07) | 0.20 (0.09) |

Note: \* n = 1 missing. UCLA, University of California, Los Angeles; WHO, World Health Organization; SD, standard deviation

Figure 2 summarizes the effects of the intervention on cognitive function. There was no significant improvement observed in verbal fluency outcomes, which was the principal outcome set a priori. However, a significant difference in improvement between the groups was observed in Logical Memory I (Intervention × Time: b = 2.71, SE = 1.30, *P* = .04).

**Figure 2.**
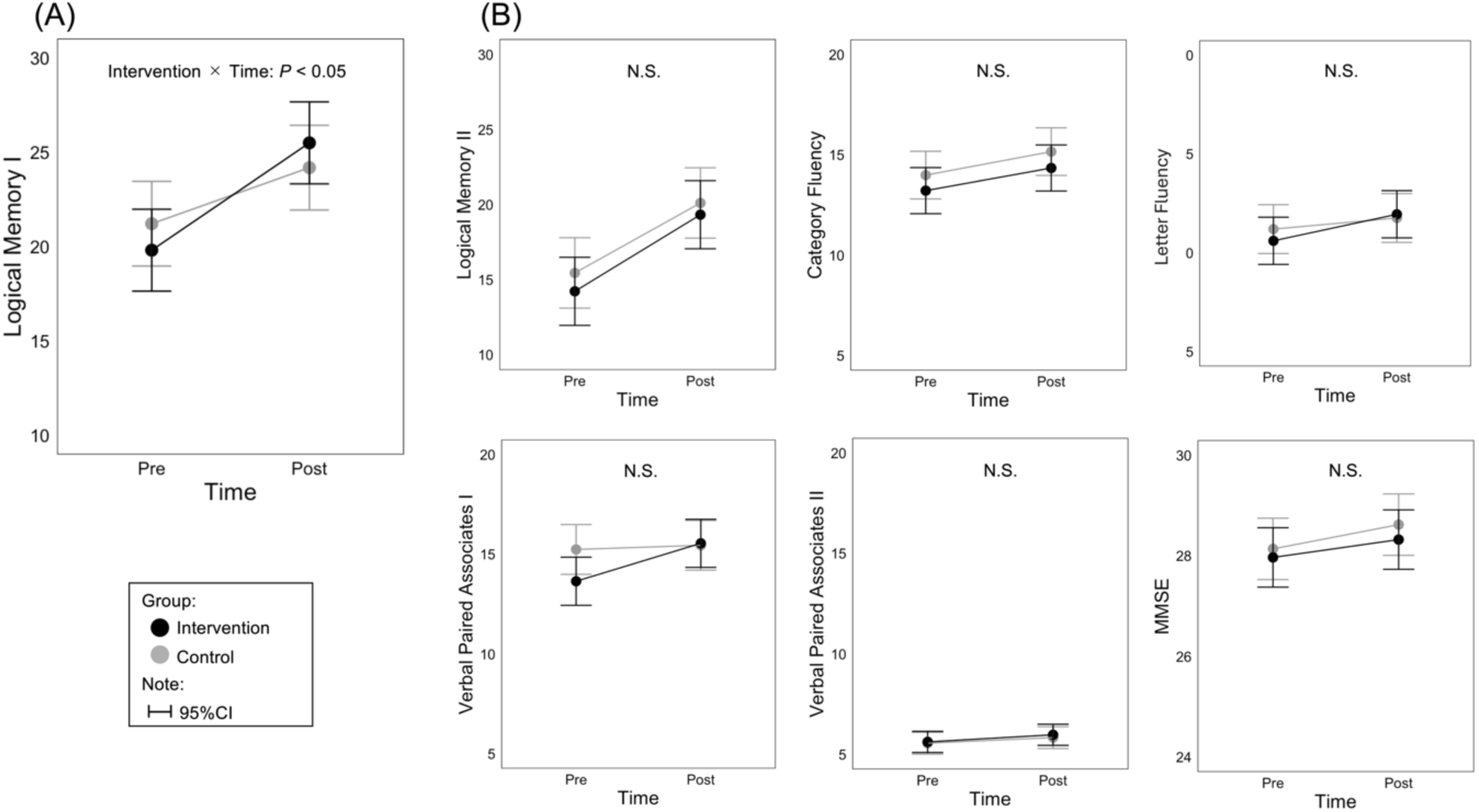
Effects of PICMOA-2 intervention on cognitive outcomes measurements. (A, B) Estimated marginal means by group and time for (A) Logical Memory I scores and (B) other cognitive outcome scores. Black (gray) dots and bars represent the marginal means and 95% confidence intervals for the intervention (control) group. PICMOA-2, Photo-Integrated Conversation Moderated by Application version 2; CI, confidence interval; NfL, neurofilament light chain; N.S., not significant.

Table 2 summarizes pre- and post-intervention scores and linear mixed-effects model results for all outcomes. No significant effects were observed on social or psychological well-being. In Verbal Paired Associates II, eight cases of examiner errors occurred, resulting in faster recall times than those specified in this study. A sensitivity analysis excluding these eight cases yielded qualitatively similar results. Figure 2 and Table 2 present the results of the analysis based on the entire dataset.

**Table 2.** Scores for all evaluation measurements at pre- and post-intervention, and effects of PICMOA-2 intervention on cognitive, social, and psychological outcome measurements.

| **Measure** | **Control pre** | **Control post** | **Intervention pre** | **Intervention post** | **Time estimate** | **Group estimate** | **Interaction estimate** |
|---|---|---|---|---|---|---|---|
| Category Fluency | 13.99 (3.05) | 15.16 (3.63) | 13.22 (2.79) | 14.34 (3.39) | 1.17 (0.45, *P* = .011) | -0.77 (0.83, *P* = .357) | -0.04 (0.62, *P* = .945) |
| Letter Fluency | 11.2 (3.54) | 11.76 (2.97) | 10.6 (3.44) | 11.95 (3.44) | 0.56 (0.4, *P* = .162) | -0.59 (0.87, *P* = .497) | 0.78 (0.55, *P* = .164) |
| Logical Memory I | 21.21 (6.08) | 24.17 (7.03) | 19.81 (5.78) | 25.48 (5.42) | 2.97 (0.93, *P* = .002) | -1.40 (1.57, *P* = .376) | 2.71 (1.30, *P* = .041) |
| Logical Memory II | 15.45 (5.87) | 20.1 (7.15) | 14.23 (5.93) | 19.32 (6.45) | 4.66 (0.94, *P* = .000) | -1.22 (1.64, *P* = .459) | 0.44 (1.31, *P* = .736) |
| Verbal Paired Associates I | 15.24 (2.97) | 15.45 (3.64) | 13.65 (3.45) | 15.55 (3.46) | 0.21 (0.62, *P* = .738) | -1.6 (0.88, *P* = .072) | 1.7 (0.86, *P* = .052) |
| Verbal Paired Associates II | 5.55 (1.21) | 5.83 (1.67) | 5.61 (1.58) | 5.97 (1.4) | 0.28 (0.27, *P* = .316) | 0.06 (0.38, *P* = .873) | 0.08 (0.38, *P* = .836) |
| Mini-Mental State Examination | 28.14 (1.64) | 28.62 (1.45) | 27.97 (1.74) | 28.32 (1.78) | 0.48 (0.3, *P* = .116) | -0.17 (0.43, *P* = .693) | -0.13 (0.42, *P* = .763) |
| Kihon Checklist | 3.54 (2.74) | 3.59 (3.09) | 3.43 (2.19) | 3.45 (2.5) | 0.15 (0.35, *P* = .678) | -0.07 (0.69, *P* = .922) | -0.07 (0.49, *P* = .892) |
| UCLA Loneliness | 17.21 (4.27) | 17.72 (5.14) | 19.52 (5.4) | 20.23 (5.57) | 0.52 (0.81, *P* = .525) | 2.31 (1.33, *P* = .085) | 0.19 (1.12, *P* = .865) |
| WHO-5 | 76.41 (13.24) | 75.72 (16.83) | 69.55 (15.58) | 68 (16.43) | -0.69 (2.47, *P* = .781) | -6.87 (4.03, *P* = .092) | -0.86 (3.44, *P* = .804) |
| Health Utilities Index 3 | 0.76 (0.19) | 0.76 (0.20) | 0.75 (0.20) | 0.74 (0.16) | 0.00 (0.03, *P* = .997) | -0.01(0.05, *P* = .861) | -0.01(0.04, *P* = .768) |
| Alternative Uses Task (S-A test) | 34.9 (12.25) | 41.07 (15.41) | 31.87 (14.13) | 38.94 (16.2) | 6.17 (1.97, *P* = .003) | -3.03 (3.77, *P* = .425) | 0.89 (2.75, *P* = .747) |

Note: Control/intervention pre- and post-values represent mean (SD), whereas time, group, and interaction estimates represent coefficients (SE, p-value).
UCLA, University of California, Los Angeles; WHO, World Health Organization; PICMOA, Photo-Integrated Conversation Moderated by Application

Figure 3A shows the estimated slope of the intervention effect conditioned on baseline NfL levels. The intervention effect was significantly positive in the higher NfL range, above the median, indicating that participants with advanced neurodegeneration exhibited a greater intervention benefit in Logical Memory I. To clarify group-specific contributions, the estimated slopes of the time effect conditioned on baseline NfL levels between the two groups were examined. The estimated time slope of Logical Memory I in the intervention group showed a significant increase across the entire NfL range, and the slope became steeper as NfL increased (Figure 3B). Conversely, the control group showed a substantial decline in the estimated slope of time as baseline NfL levels increased.

**Figure 3.**
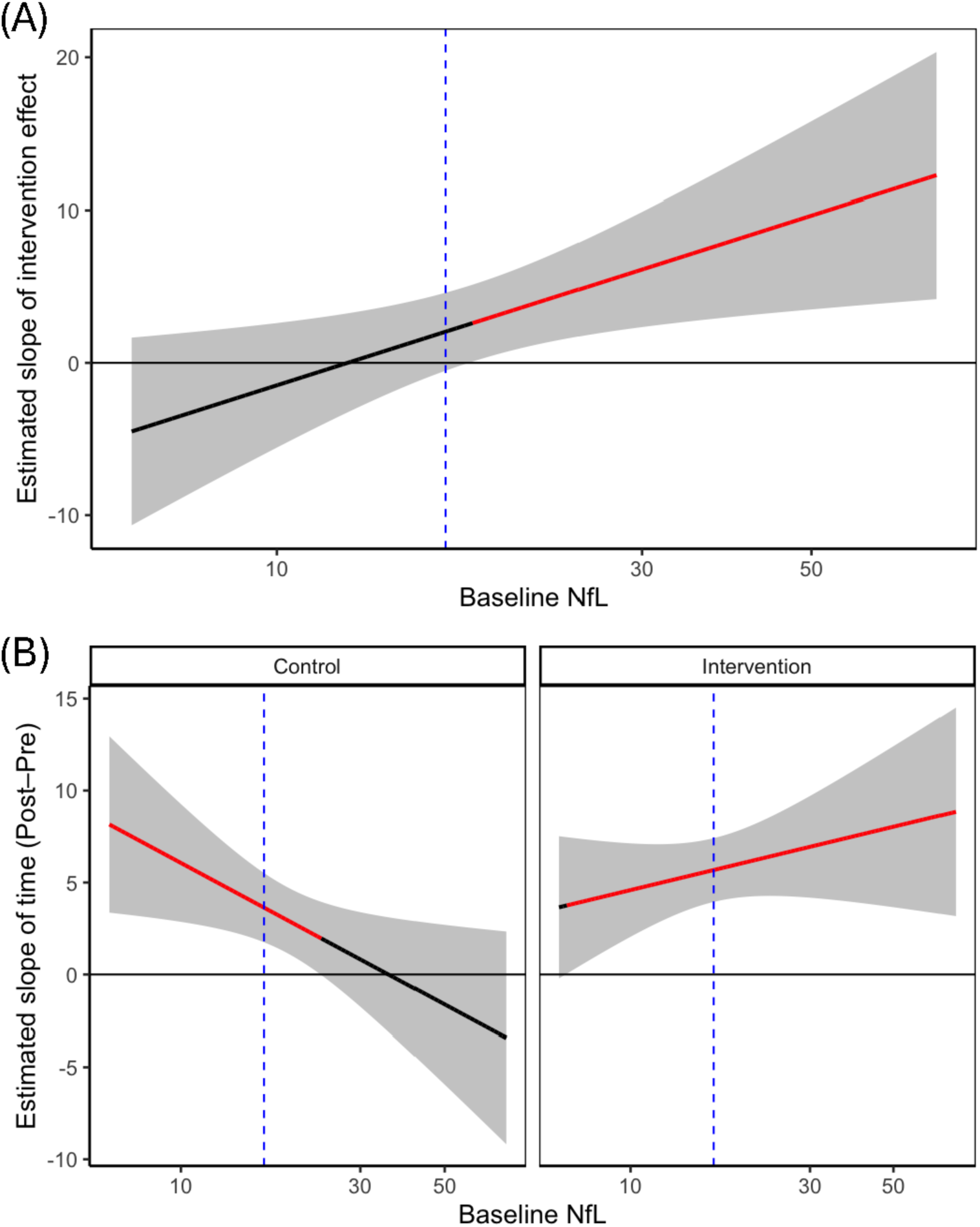
Intervention effect on Logical Memory I conditioned on baseline NfL status, with supporting subgroup analyses. (A) Estimated slope of the intervention effect by baseline NfL level. (B) The estimated slope of time by NfL level. The slopes are represented by bold lines: red segments indicate significance at given baseline NfL levels, whereas black segments indicate statistical non-significance. The gray ribbon indicates the 95% confidence interval. Blue dotted lines indicate the median of observed NfL levels. NfL, neurofilament light chain.

Regarding plasma tau and tau levels in NDEVs, no three-way interaction between group and time was observed for any cognitive outcome.

## 4. DISCUSSION

This study investigated the cognitive effects of the PICMOA-2, a remote group conversational intervention, and explored whether intervention responses varied according to baseline neurodegeneration-related biomarkers. To our knowledge, this is the first study to examine blood-based neurodegeneration-related biomarkers as potential effect modifiers of a remote social intervention, thereby extending this neurobiological approach to digital non-pharmacological intervention research. This study advances our understanding of the potential cognitive benefits of remote social interaction and their variability across different degrees of underlying neurodegeneration. The findings highlight the potential value of remote social engagement interventions despite signs of underlying neurodegeneration.

### 4.1 Intervention Effects on Immediate Recall Performance

Our results revealed that a web-based structured group conversation intervention helped maintain immediate recall performance in Logical Memory I, a measure of short-term episodic memory. Previous RCTs on social interaction reported improvements in memory function, such as maintaining story immediate recall through internet-based conversational intervention in the mild cognitive impairment subgroup [28], strengthening working memory through Go intervention [29], and improving episodic memory in a volunteer reading picture book program [30]. Complementing these intervention findings, observational studies also support the link between social isolation and memory loss [31–33]. Our results are consistent with this body of evidence and further suggest the potential of digitally delivered conversational interventions to preserve episodic memory function in older adults.

Episodic memory refers to memories of past events and experiences. Memory processing is commonly divided into three stages: encoding, consolidation, and retrieval. In the present trial, the observed improvement in immediate recall most likely reflected more effective encoding and retrieval, supported by verbal working memory processes such as selective attention to narrative content and short-term maintenance/manipulation, rather than consolidation processes that typically underpin delayed recall. Conversational activity repeatedly recruits encoding, retrieval, and re-encoding by directing attention to others’ utterances and holding them in the working memory for semantic processing, retrieving related events and appropriate vocabulary, and tailoring responses to the conversational context. It has been shown that the cognitive-control and selective-attention processes that support successful encoding and retrieval are subserved by the fronto-parietal system (especially lateral prefrontal cortex and posterior parietal cortex), whereas relational binding for episode indexing and the read-out that drives cortical reinstatement are subserved by the hippocampus [34–37].

Consistent with the idea that conversation places demands on these processes, prior exploratory magnetic resonance imaging (MRI) analyses following a 12-week, in-person group conversation intervention reported greater resting-state functional connectivity between the left inferior frontal gyrus and semantic/executive regions [38], larger gray-matter volume in lateral prefrontal and parahippocampal/hippocampal regions [39], and higher fractional anisotropy in frontal pathways [40]; these group differences in the brain co-occurred with improvements in verbal fluency, reflecting executive control and verbal abilities. Additionally, a multimodal MRI study reported that a higher social comparison orientation for opinion—a trait plausibly linked to habitual engagement in cognitively demanding activities—was associated with larger hippocampal volume, stronger hippocampal functional connectivity, greater fractional anisotropy in the hippocampal cingulum, and higher global cognitive performance [41]. Overall, these findings support a frontoparietal control account with conjoint hippocampal engagement as a plausible mechanism for the beneficial effects observed in the present trial. Given the lack of improvement in delayed recall, the intervention dose may have been insufficient to enhance consolidation or strengthen memory traces to a level that would improve delayed recall performance. Future studies should test longer and more intensive interventions.

### 4.2 Intervention Effects Varied by Baseline NfL

A novel finding was that immediate recall performance was significantly preserved or enhanced in individuals with elevated baseline NfL levels after the intervention. A higher baseline NfL, a marker of axonal injury, showed a sharper decline in the estimated time effect on immediate recall in the control group; this decline was significantly alleviated in the intervention group.

A recent observational study using plasma total tau as a marker of neurodegeneration suggested that larger social networks may contribute to greater resilience to neurodegeneration in memory function [42]. The present study extends this observational evidence by suggesting that an intervention promoting social engagement may mitigate subsequent cognitive decline associated with neuroaxonal injury. These findings highlight the potential value of remote social engagement interventions despite signs of underlying neurodegeneration.

According to the concept of cognitive reserve, the cognitive consequences of a given degree of neuropathology may vary depending on the efficiency and flexibility of neural networks and the capacity to recruit alternative neural circuits [43–44]. As discussed in the previous section, conversational activities repeatedly engage multiple cognitive processes, and may influence the structure and function of the neural systems supporting these processes. Such potential neural adaptations may have contributed to cognitive resilience in the presence of axonal injury, thereby mitigating subsequent cognitive decline.

In contrast, a previous short-term (12-week) face-to-face conversational intervention [11] by our research team showed beneficial effects on verbal fluency among individuals with lower baseline plasma NfL levels. Relatively preserved neural substrates may have facilitated short-term cognitive gains in the previous trial, whereas the longer observation period in the present trial may have allowed the protective effects of conversational intervention against cognitive decline to become more apparent. However, given the differences in intervention modality and duration between the two trials, the contrasting findings cannot be attributed to any single factor.

### 4.3 Potential Influence of Conversation Format on Verbal Fluency Outcomes

No effects on verbal fluency outcomes were observed, which is the principal outcome set based on the results of prior face-to-face conversational interventions by the research team [10, 11]. Possible reasons and challenges for this finding may be differences between face-to-face and remote conversations.

Face-to-face conversations involve smooth and shorter turn-taking with fluent overlap, while online conversation involves overall slower turn-taking and subtle lags [45]. Moreover, noise and degraded speech offer additional cognitive load, leading to a decline in speech recognition [46]. Face-to-face conversation may sharpen rapid word recall through smooth, continuous, and uninterrupted turn-taking. In contrast, the slower turn-taking and burden of delays, lags, and degradation in conversations unique to remote settings may have weakened the effectiveness of training for rapid word searches and made participants prone to losing phonetic cues. This may result in the reduced activation of phonological and word retrieval during conversations. Although remote settings may not interrupt the intervention effects on episodic memory, they may have impacted pace-dependent and phonological tasks such as verbal fluency in this study.

### 4.4 Clinical Implications and Limitations

This trial extends the application of blood-based neurodegeneration-related biomarkers as potential effect modifiers to digital non-pharmacological intervention research. Importantly, the cognitive benefits observed among individuals with elevated baseline NfL levels suggest that remote conversational interventions may have potential value for older adults at increased risk of cognitive decline. These findings provide a basis for further investigation of dementia prevention strategies that account for individual neurodegenerative status.

Notably, the remote implementation of this trial offered clear advantages over traditional face-to-face delivery. Remote conversations are a widely scalable option, especially for those with limited mobility, caregiving responsibilities, and geographic constraints, whereas face-to-face interventions are often hindered by geographical, physical, and logistical limitations. Given that episodic memory decline is often an early symptom of dementia, delaying this decline through non-pharmacological remote interventions may have clinically meaningful benefits.

However, since this trial targeted a clinically healthy population, generalizability to MCI and other high-risk populations and effects on MCI or dementia remain unclear. Additionally, although the intervention improved short-term episodic memory, there were no significant effects on global cognitive function, frailty, or psychosocial outcomes, possibly due to the 6-month duration. Future studies should evaluate long-term effects on the incidence of dementia and broader indicators in large-scale trials to validate these findings. Although additional evidence is required, advancing online conversation interventions to prevent cognitive decline is a reasonable next step.

### 4.5 Conclusions

This study demonstrated that a structured web-based group conversation intervention for 6 months resulted in significant maintenance of immediate recall. Moreover, the observed three-way interaction between group, time, and baseline NfL levels suggests that the intervention can improve episodic memory even in individuals with advanced neurodegeneration. These results highlight the potential benefits of web-based remote conversational interventions and suggest that the sign of neurodegeneration at baseline may not preclude such benefits.

## Acknowledgments

This study was conducted as a collaboration project involving RIKEN, the municipal government of Kishiwada, and Nobana Co., Ltd. We thank all participants and research team members, especially Nobana Co., Ltd.—Masahide Tomita, Shinzo Masaki, Masumi Minoda, Chie Murata, and Kazu Shinbara—and to the RIKEN team—Sachiko Iwata, Yukiko Mizutani, Hiroyuki Taira, Kazuhiro Tamura, Tomoko Suzuki, and Kiyoshi Sato—for their support throughout the study. Generative AI was used to assist with language editing and development of R code.

## Data Availability

The data are available from the corresponding author upon reasonable request.

## Abbreviations

AD: Alzheimer’s disease
MCI: mild cognitive impairment
RCT: randomized controlled trial
PICMOR: Photo-Integrated Conversation Moderated by Robot
PICMOA: Photo-Integrated Conversation Moderated by Application
PICMOA-2: Photo-Integrated Conversation Moderated by Application, version 2
NfL: neurofilament light chain
NDEV: neuron-derived extracellular vesicle
NDEV-Tau: neuron-derived extracellular vesicle–associated tau
MRI: magnetic resonance imaging

